# Divergent trajectories of chronic kidney disease in five Asian countries, 1990–2023: separating the effects of population growth, ageing, and incidence and mortality rates, with age and sex patterns (Global Burden of Disease Study 2023)

**DOI:** 10.64898/2026.12.21.26371177

**Authors:** Tingting Zhao, Li Gang, Lei Zhang, Luxin Kou, Jinquan Xu, Xin Wang, Xiaochen Feng, Peng Lian

**Author notes:** Corresponding author: Peng Lian, Master of Medicine, Attending Physician, Emergency Intensive Care Unit (EICU), Affiliated Zhongshan Hospital of Dalian University, Dalian 116001, China. MD = Doctor of Medicine; MMed = Master of Medicine.

## Abstract

Chronic kidney disease is among the fastest-rising causes of death in Asia, yet national trajectories are described by level rather than mechanism. We asked why the burden changes, on which side—incidence or mortality—and which subgroups diverge in five Asian countries. Using data from the Global Burden of Disease Study 2023 for China, Japan, India, Indonesia, and Uzbekistan (adults ≥20 years, 1990–2023), we decomposed changes in case and death counts into population growth, ageing, and rate effects separately for incidence and mortality, examined age, period, and cohort patterns under two estimators, and assessed sex differences through simulated-draw scenarios with correlation sensitivity analysis, grading the sex findings as indicative evidence. China and India showed improvement on both sides: China’s mortality net drift was −3.37% per year, with strongly negative rate effects offsetting a demographic push approximately four times the net change. Japan combined flat incidence with mortality-side improvement (net drift −2.36% per year); its rising crude mortality-to-incidence ratio was a compositional artefact of ageing. Only Indonesia showed positive rate effects on both sides, with mortality rising at 2.42% per year at ages 20–39. Uzbekistan was borderline, with artefact concerns. The sex structure formed a two-sided mirror: male mortality excess (permutation tail P = 0.0005) and female incidence excess (tail P = 0.023–0.027). Chronic kidney disease burden change in Asia is not one rising story at different speeds but three configurations of demography, rates, age patterns, and sex. Pattern-aware surveillance identifies different intervention entry points; Indonesia’s young-adult signals warrant prospective confirmation.

## Introduction

Chronic kidney disease (CKD) is among the fastest-rising non-communicable causes of death and disability worldwide [1]. Asia carries a disproportionate share: within the GBD 2023 estimates analysed here, China and India alone accounted for an estimated 152 million and 138 million prevalent cases among adults aged 20 years and older in 2023, and the five countries examined span nearly the full development gradient of the continent. Understanding why the burden evolves differently across countries has direct implications for prevention, screening, and kidney replacement therapy planning [2,3].

The regional contours of the Asian CKD burden have recently been established. Chun and colleagues, analysing GBD 2023 across the five GBD Asian regions, documented pronounced heterogeneity: age-standardised CKD mortality reached 24.73 per 100,000 (95% uncertainty interval 19.98–29.83) in Southeast Asia versus 7.46 (6.34–8.79) in East Asia, alongside divergent age and sex patterns [4]. Complementary single-country analyses, most extensively for China, have applied decomposition or age-period-cohort (APC) techniques [5]. Existing evidence stops at one of two limits: regional description that aggregates away national trajectories, or single-country analyses that cannot separate shared from country-specific components of change.

Three questions remain. First, how much of the rise in CKD deaths and cases is attributable to population growth, ageing, and rate changes—and do the rate changes operate on the incidence side, the mortality side, or both? Second, can cohort and age-gradient signatures of countries at different transition stages be distinguished when APC is applied in parallel under estimable-function discipline? Third, are descriptive reports of sex-pattern reversals [4] robust when uncertainty is propagated at the draw level rather than read off point estimates? Identical rises in total burden can imply opposite policy responses depending on which component drives them.

We address these questions for China, Japan, India, Indonesia, and Uzbekistan—one country sampled from each GBD Asian region—in adults aged 20 years and older, 1990–2023. We combine a dual-side Shapley decomposition of population growth, ageing, and rate effects on the incidence and mortality sides; a dual-estimator APC analysis anchored on estimable functions; and a sex-stratified module evaluating male-to-female rate ratios with draw-derived probabilities under a study-defined conclusion-grading scheme. The aim is to move from how high the burden is to why it rises, on which side, and in which subgroups.

## Materials and Methods

### Data sources and population

Data were obtained from the Global Burden of Disease Study 2023 (GBD 2023) through the GBD Results Tool [1,6]. We analysed five Asian countries—China, Japan, India, Indonesia, and Uzbekistan—selected under a one-country-per-GBD-region sampling frame so that each country represents one of the five GBD Asian regions (East Asia, high-income Asia Pacific, South Asia, Southeast Asia, and Central Asia, respectively); the bounds on generalisability implied by this frame are addressed in the Limitations.

Estimates were retrieved for six measures (deaths, disability-adjusted life-years [DALYs], incidence, prevalence, years of life lost [YLLs], and years lived with disability [YLDs]); for chronic kidney disease (CKD) and its five underlying causes in the GBD cause hierarchy (type 1 diabetes mellitus, type 2 diabetes mellitus, hypertension, glomerulonephritis, and other and unspecified causes); by sex (male, female, and both); for all years 1990–2023; and for 15 five-year age groups from 20–24 to 90–94 years plus the open-ended 95+ group, in both number and rate metrics. The Socio-demographic Index (SDI) for 2023 was taken from the GBD 2023 covariate release [7]. Because the GBD Results Tool does not issue persistent query identifiers for every download batch, reproducibility is supported by a complete registry of query parameters (Supplementary Table S1). Data rows for Taiwan, China, which are exported within the same files as the national-level China estimates, were identified and excluded before analysis; all results reported here pertain to the national-level estimates for China.

### Case definition and population frame

We analysed GBD 2023 CKD estimates [1] within an investigator-defined frame restricted to adults aged 20 years and older. All totals (trends, decompositions, Table 1) were computed as the sum over 15 five-year age groups from 20–24 to 90–94 years plus 95+; GBD “All ages” rows were never used, because the under-20 contribution can be substantial—up to 77.7% of type 1 diabetes–attributed CKD incidence among Indian males (Supplementary S1).

**Table 1.**
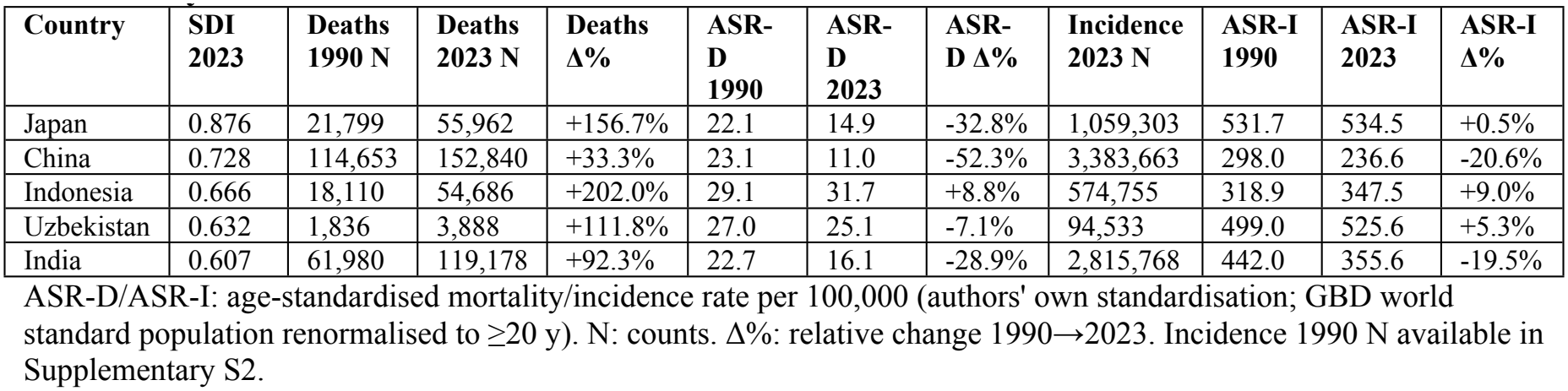
CKD burden overview in five Asian countries (adults ≥20 years), 1990 and 2023, ordered by SDI 2023.

| **Country** | **SDI 2023** | **Deaths 1990 N** | **Deaths 2023 N** | **Deaths Δ%** | **ASR-D 1990** | **ASR-D 2023** | **ASR-D Δ%** | **Incidence 2023 N** | **ASR-I 1990** | **ASR-I 2023** | **ASR-I Δ%** |
|---|---|---|---|---|---|---|---|---|---|---|---|
| Japan | 0.876 | 21,799 | 55,962 | +156.7% | 22.1 | 14.9 | -32.8% | 1,059,303 | 531.7 | 534.5 | +0.5% |
| China | 0.728 | 114,653 | 152,840 | +33.3% | 23.1 | 11.0 | -52.3% | 3,383,663 | 298.0 | 236.6 | -20.6% |
| Indonesia | 0.666 | 18,110 | 54,686 | +202.0% | 29.1 | 31.7 | +8.8% | 574,755 | 318.9 | 347.5 | +9.0% |
| Uzbekistan | 0.632 | 1,836 | 3,888 | +111.8% | 27.0 | 25.1 | -7.1% | 94,533 | 499.0 | 525.6 | +5.3% |
| India | 0.607 | 61,980 | 119,178 | +92.3% | 22.7 | 16.1 | -28.9% | 2,815,768 | 442.0 | 355.6 | -19.5% |

ASR-D/ASR-I: age-standardised mortality/incidence rate per 100,000 (authors' own standardisation; GBD world standard population renormalised to ≥20 y). N: counts. Δ%: relative change 1990→2023. Incidence 1990 N available in Supplementary S2.

### Age standardisation

Because official GBD age-standardised rates use the all-age world standard, we computed all age-standardised rates (ASRs) ourselves using GBD 2021 world standard weights renormalised to ages 20 years and older [8] (weights in S2 Data). Cross-checks against official age-standardised rows showed a median relative deviation of 1.4% for deaths, and residual discrepancies for incidence and prevalence were fully explained by the under-20 share (Supplementary S1). The complete self-computed ASR table is provided in Supplementary S2.

### Module A: dual-side decomposition of burden change

For each country, sex, and cause, we decomposed the 1990–2023 change in total counts into three components—population growth, population ageing, and change in the epidemiological rate—using a three-factor Shapley-value decomposition averaged over all six factor orderings; this construction guarantees exact additivity, and the maximum absolute closure error in our implementation was 1.5 × 10⁻⁸ [9]. The same framework was applied separately to incidence counts, yielding the incidence-side rate effect, and to death counts, yielding the mortality-side rate effect. Two interpretive disciplines were fixed before analysis. First, in GBD 2023, CKD mortality and CKD incidence are modelled in separate frameworks (the Cause of Death Ensemble model, CODEm, and DisMod-MR, respectively) with distinct data sources, covariates, and priors [1]; a mortality-side rate effect is therefore not equivalent to a decline in case fatality or an improvement in survival, and mechanistic interpretations are deferred to the Discussion. Second, classification thresholds were analyst-defined on 26 October 2026, before the analysis was run; they were not externally preregistered: with the rate-effect share s defined as the rate component divided by the total change in counts, s > +0.25 denotes a dominant positive rate effect, s < −0.25 denotes a negative (improvement-direction) rate effect, and |s| ≤ 0.25 denotes a demographically driven/intermediate pattern. A post hoc sensitivity analysis repeated the classification at thresholds of ±0.20 and ±0.30; the continuous rate-effect shares and original decomposition outputs were retained unchanged (S2 Data). Rate effects were further partitioned across the five subcauses by exploiting the linearity of the Shapley operator. Because the residual “other and unspecified” category accounted for up to 54.7% of CKD deaths (Uzbekistan, 2023, ≥20 y population frame), a study-defined sensitivity decomposition excluding this category was performed for all countries. Age-specific contributions to the rate component were calculated by exploiting the linearity of the Shapley operator, so that they sum exactly to the overall rate effect [9]. As corroborating evidence bearing on the two sides, we report the mortality-to-incidence (M/I) ratio and the YLL-to-YLD ratio alongside the decomposition [1].

### Module B: age-period-cohort analysis

Age-period-cohort (APC) panels comprised fifteen five-year age groups (20–24 to 90–94 years; the open-ended 95+ group was excluded because it has no unique cohort membership) and seven periods (1990–94 through 2015–19, plus a four-year terminal period, 2020–23). Birth cohorts were constructed as overlapping period-minus-age bands, yielding 21 cohorts with observed age–period midpoints spanning 1899.5–1999.0; the terminal midpoint therefore accounts for the four-year period. Annual rates within each period were averaged arithmetically. Under the disclosed independent-annual-error scenario, the variance of a period mean rate was calculated as mean(SD_y²)/n_y, and log-scale precision was approximated as r²/Var(mean rate). Two estimators were fitted to each panel: the intrinsic estimator (IE), implemented as the minimum-norm (Moore–Penrose) solution of the full-indicator model [10], and a custom Bayesian APC model with second-order random-walk priors [11], fitted in a weighted log-Gaussian framework with generalised cross-validation (GCV) hyperparameter selection. The Bayesian implementation is not standard R-INLA/BAPC: it uses a weighted log-Gaussian approximation rather than a Poisson likelihood, and GCV grid search (0.001–1,000,000) rather than INLA integration or marginal-likelihood search; no selected model lay on the expanded grid boundary. Net and local drift were estimated by equally weighted regressions on period midpoints, not population- or person-time-weighted regressions.

Because APC linear trends are not identifiable, inference was anchored on estimable functions—net drift, local (age-specific) drift, and second-difference curvatures—which do not depend on the identifying constraint. Cohort rate ratios are displayed for completeness only, with the explicit caveat that their levels and the partition of linear trend between period and cohort depend on the constraint chosen. Agreement between estimators was assessed using net-drift sign and Spearman correlation between local-drift curves. Concordance and discrepancies were reported for all analysis units; disagreement was not an exclusion criterion. Hierarchical clustering of local-drift profiles was used strictly as a descriptive grouping device.

### Module C: sex-stratified analysis

Because the GBD Results Tool provides only the mean estimate and its 95% uncertainty interval, draws were simulated: for each country–age–measure–cause cell, 1,000 draws of log(rate) were generated from a normal distribution with standard deviation (log upper − log lower)/3.92; correlation between male and female draws within a cell was imposed through a Cholesky factor at four levels (ρ ∈ {0, 0.3, 0.5, 0.7}); and the simulation seed (20261026), algorithm, and back-check diagnostics are disclosed in Supplementary S6 (the median relative deviation between simulated and theoretical intervals was 1.02%).

The two five-year age groups within each ten-year band shared a normal deviation, representing a complete-positive within-band age-correlation scenario; the 1990 and 2023 endpoints were simulated independently. Neither assumption represents the unavailable IHME covariance. Sex-specific rates were aggregated into eight ten-year bands (20–29 to 90+ years) using population weights derived from the point estimates. The primary quantity was the within-draw distribution of the male-to-female (M/F) rate ratio; each cell is summarised by the draw-derived probability P(M/F > 1). For multi-cell summaries we used a draw-level sign-flip permutation procedure (2,000 replicates) with a signed-sum statistic—the sum of cell-level median log M/F ratios—and independent sign flips across the 40 country–age cells under an exchangeability assumption. One-sided tail probabilities used the plus-one Monte Carlo correction, (1 + exceedances)/(2,000 + 1); doubled, bounded two-sided Monte Carlo P values were also exported. Benjamini–Hochberg flags across draw-derived cell tails were used only as descriptive rankings, not as formal false-discovery-rate control [12]. ‘Reversal’ was defined on two separate tracks: a cross-sectional definition (female rate exceeding male rate in 2023) and a trend definition (the female relative increase exceeding the male increase between 1990 and 2023), and the two tracks are reported separately. As verified IHME draws were not available to this study, all findings of this module are reported as indicative evidence under simulated-draw scenarios, following a study-defined conclusion-grading scheme.

### Reporting and reproducibility

This study follows the Guidelines for Accurate and Transparent Health Estimates Reporting (GATHER) [13]; the completed checklist is provided in Supplementary S7. Data and code availability are described in the Data Availability Statement. The use of GBD data complies with the Institute for Health Metrics and Evaluation’s Free-of-Charge Non-Commercial User Agreement.

Ethics approval: The study uses publicly available, de-identified GBD 2023 estimates and does not involve human participants, identifiable data, or animal experiments; institutional review board approval and informed consent were therefore not required.

Consent for publication: Not applicable.

### Use of large language models

During manuscript preparation, a large language model–based assistant (WorkBuddy, Moonshot AI) was used for programming assistance, draft organization, and language editing; all statistical analyses were performed in Python. DOI and bibliographic metadata were checked against Crossref, PubMed, or publisher records, and numerical statements against analysis outputs. The authors are responsible for independently verifying the final manuscript, data, code, and reference-to-claim correspondence.

## Results

### Burden overview, 1990 and 2023

Table 1 presents the five countries ordered by SDI in 2023, from Japan (0.876) to India (0.607). Absolute CKD death counts among adults aged 20 years and older rose in all five countries between 1990 and 2023, most steeply in Indonesia (+202.0%) and least steeply in China (+33.3%). Age-standardised mortality rates, in contrast, diverged across the SDI gradient: China (−52.3%), Japan (−32.8%), and India (−28.9%) recorded large declines, Indonesia recorded an increase (+8.8%, to 31.7 per 100,000), and Uzbekistan recorded a small decline (−7.1%). Age-standardised incidence rates fell in China (−20.6%) and India (−19.5%), were essentially flat in Japan (+0.5%), and rose in Indonesia (+9.0%) and Uzbekistan (+5.3%). Rising counts alongside divergent standardised rates indicate that demographic growth and epidemiological rate changes are pulling in different directions, which the decomposition below quantifies.

Figure 1 displays the 1990–2023 trajectories of age-standardised mortality and incidence, ordered by SDI; the divergence in Table 1 appears as a progressive fanning-out of the mortality panels after the mid-2000s. Two short-run features are noted descriptively: a spike in Indonesia’s mortality during 2019–2021 and a spike in Uzbekistan’s around 2005 (Supplementary S5); their interpretation is reserved for the Discussion.

**Fig 1.**
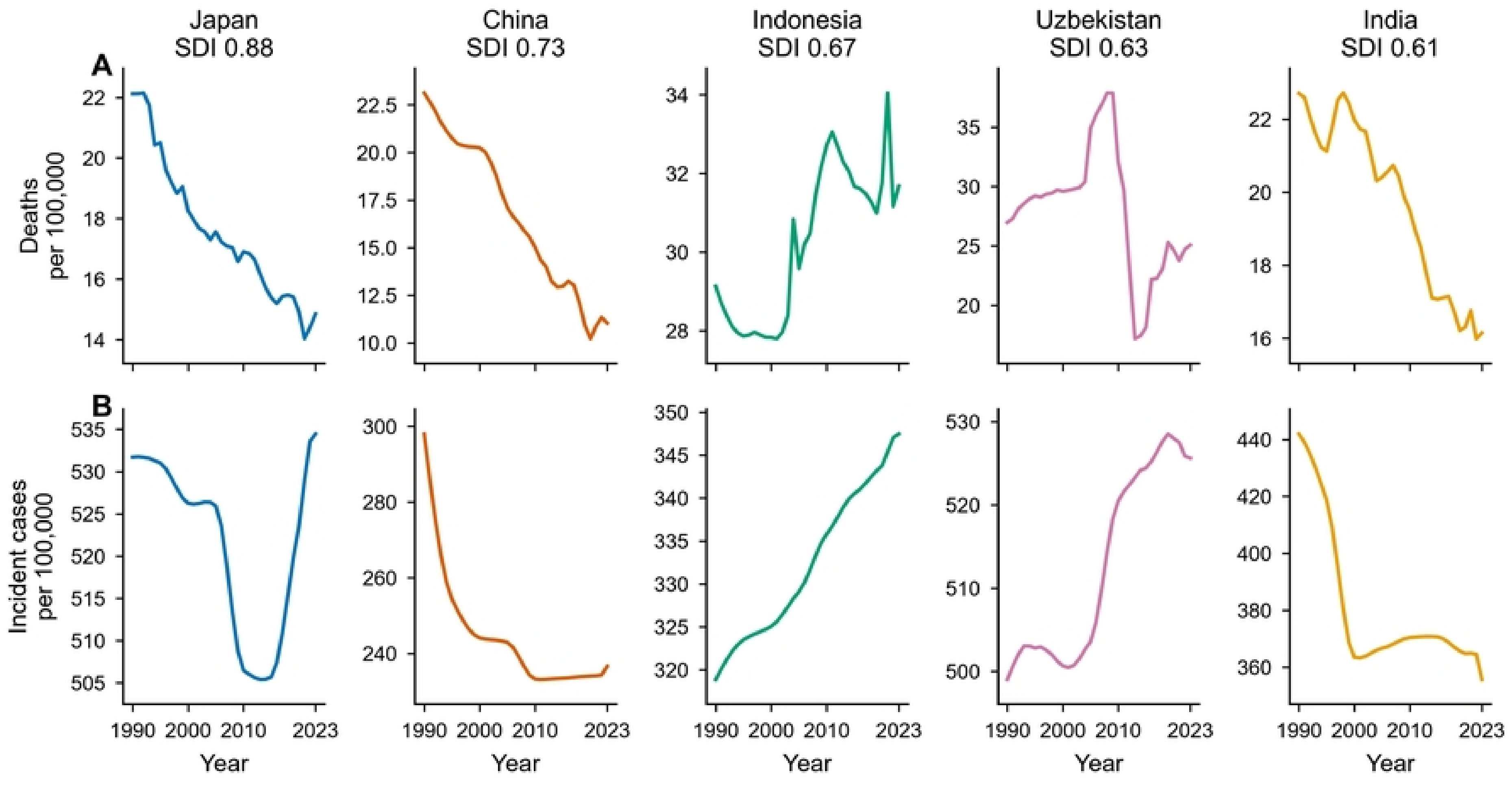
Age-standardised (≥20 y) CKD mortality and incidence rates, five Asian countries, 1990–2023. Panels ordered by SDI 2023. ASRs computed in-house against the GBD world standard population renormalised to ages ≥20 years (GBD 2021 weights; authors’ own standardisation).

### Dual-side decomposition of burden change

Figure 2 shows the Shapley decomposition of the 1990–2023 change in death and incidence counts. In China, the combined demographic push was approximately four times the net change in deaths and was more than offset by a strongly negative mortality-side rate effect (s_D = −2.996); the incidence-side effect was also negative (s_I = −0.331). India likewise showed negative effects on both sides (s_I = −0.339; s_D = −0.631). In both countries the residual other-and-unspecified category dominated the mortality-side component (−56,337 and −13,785 deaths), with type 2 diabetes the largest named contributor in China. Japan was demographically driven on the incidence side (s_I = +0.031) with a negative mortality-side rate effect (s_D = −0.334) led by type 2 diabetes (−4,531). Indonesia was the only country with positive rate effects on both sides (s_I = +0.084; s_D = +0.144). In Uzbekistan the mortality-side share (s_D = −0.238) fell 0.012 short of the −0.25 threshold—a borderline classification disclosed per the study-defined rule, requiring artefact-first scrutiny. Age attribution located the mortality-side rate effect at ages 75–84 in Japan, 65–79 in China, 60–74 in India, 45–59 in Indonesia, and 50–64 in Uzbekistan.

**Fig 2.**
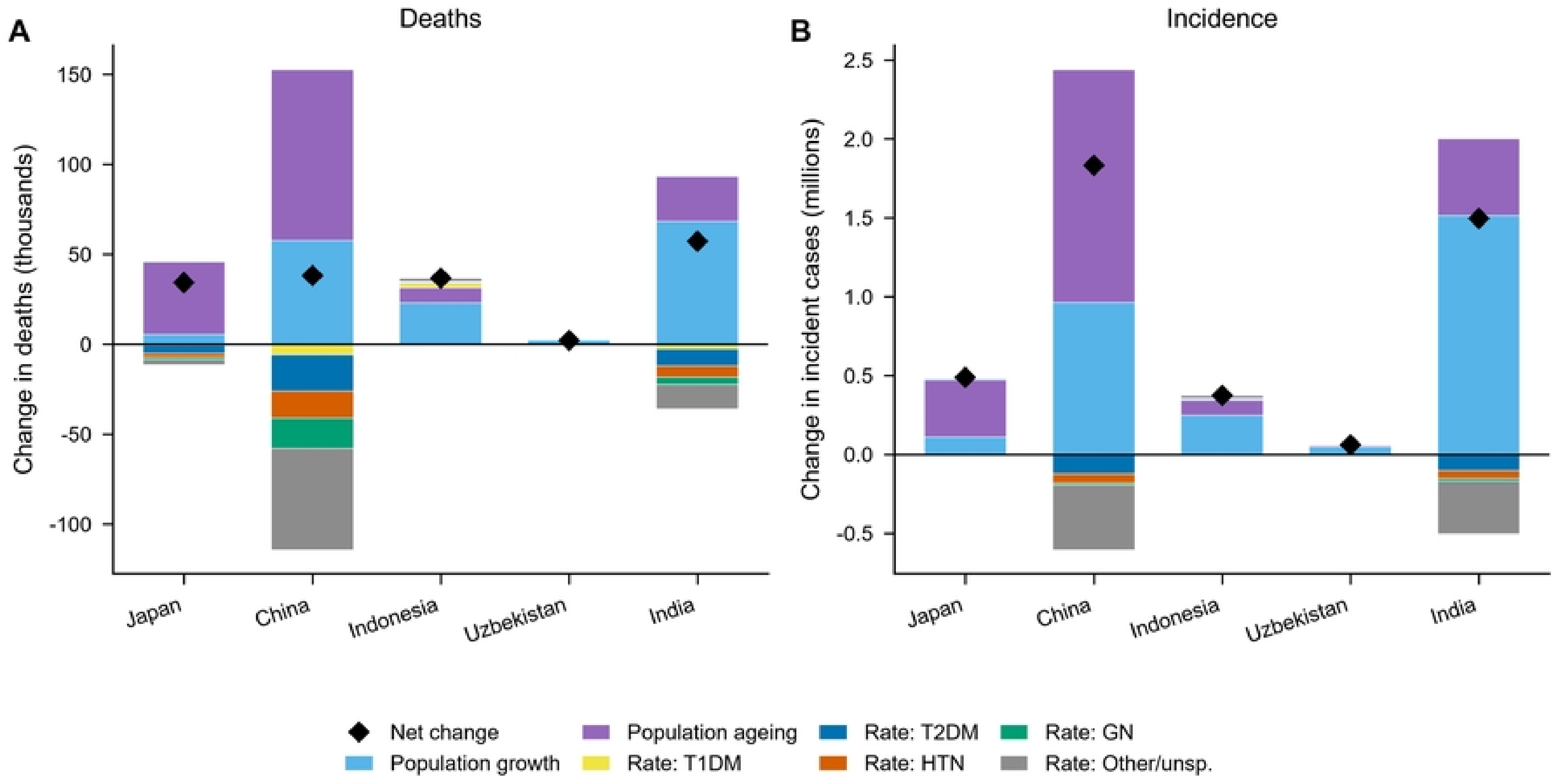
Shapley decomposition of the 1990→2023 change in CKD death (left) and incidence (right) counts into population growth, population ageing, and the epidemiological rate effect (split by subcause). Both sexes, ages ≥20 years. Diamonds mark the net change.

Figure 3 maps the countries in the plane of incidence-side and mortality-side rate-effect shares. Three patterns emerge: dual-side improvement (China, India), stable incidence with mortality-side improvement (Japan), and demographically driven/intermediate (Indonesia; Uzbekistan borderline). In the post hoc threshold-sensitivity analysis only Uzbekistan’s mortality-side classification changed (S2 Data); the sensitivity decomposition excluding the other-and-unspecified subcause left all ten classifications unchanged. The corroborating ratios were directionally consistent in four of five countries: the YLL/YLD ratio fell in China (4.50 to 1.71), India, Uzbekistan, and Japan but rose in Indonesia (4.95 to 5.76), the only country whose burden shifted toward the fatal end. Japan’s crude M/I ratio rose (0.038 to 0.053) even as the mortality-side rate effect was negative; because the M/I ratio is confounded by age structure, this conflict is reported here without mechanistic interpretation and taken up in the Discussion.

**Fig 3.**
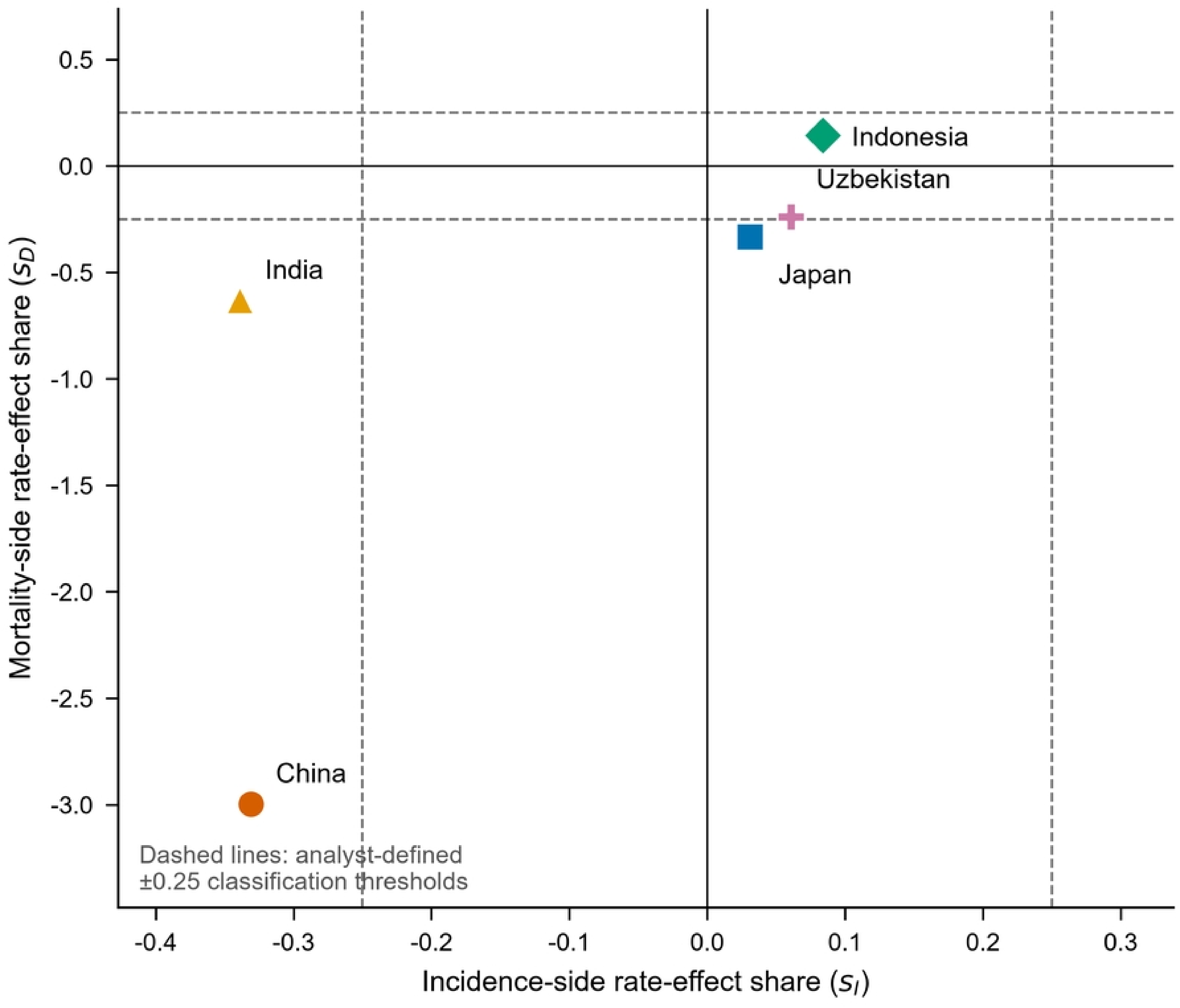
Dual-side pattern map (both sexes, 1990→2023). Incidence-side (x-axis) and mortality-side (y-axis) rate-effect shares (rate component divided by net change). Dashed lines: study-defined ±0.25 classification thresholds.

### Age-period-cohort patterns

Figure 4 presents the age-specific local-drift curves, which are estimable functions and constitute the primary age-pattern evidence. Cohort rate-ratio curves are provided for completeness in Supplementary Figure S3-4; their levels and the partition of linear trend between period and cohort depend on the identifying constraint, and they were not used to assign country patterns. Using the Bayesian APC estimates, net drift in mortality was steepest in China (−3.37% per year), followed by Japan (−2.36%), Uzbekistan (−1.08%), and India (−1.07%), and was positive only in Indonesia (+0.93%); the corresponding incidence net drifts were −0.62%, −0.08% (essentially flat), +0.19%, −0.42%, and +0.22%, respectively. Mean local drifts at ages 20–39 and 75 years and older showed pronounced age gradients: China −5.54% versus −1.34% per year; Japan −2.91% versus −1.30%; India −0.98% versus −0.63%; Uzbekistan −1.42% versus +0.15%; and Indonesia +2.42% versus −0.66%, the only reversed mortality gradient. Across the 30 analysis units, net-drift signs were concordant and local-drift Spearman correlations ranged from 0.836 to 1.000; the minimum occurred for Indian female mortality. Four of the 450 age-specific analysis cells had opposite local-drift signs between estimators: Chinese male incidence at 85–89 years, Indonesian female mortality at 75–79 years, and Uzbekistani mortality at 70–74 years (both sexes) and 75–79 years (males). These isolated discrepancies are reported in full in Supplementary S3 and are not interpreted as directional age effects. Descriptive grouping of the standardised local-drift profiles separated {China, Japan, India} from {Uzbekistan, Indonesia} (Figure S3-3), broadly convergent with the module A typology.

**Fig 4.**
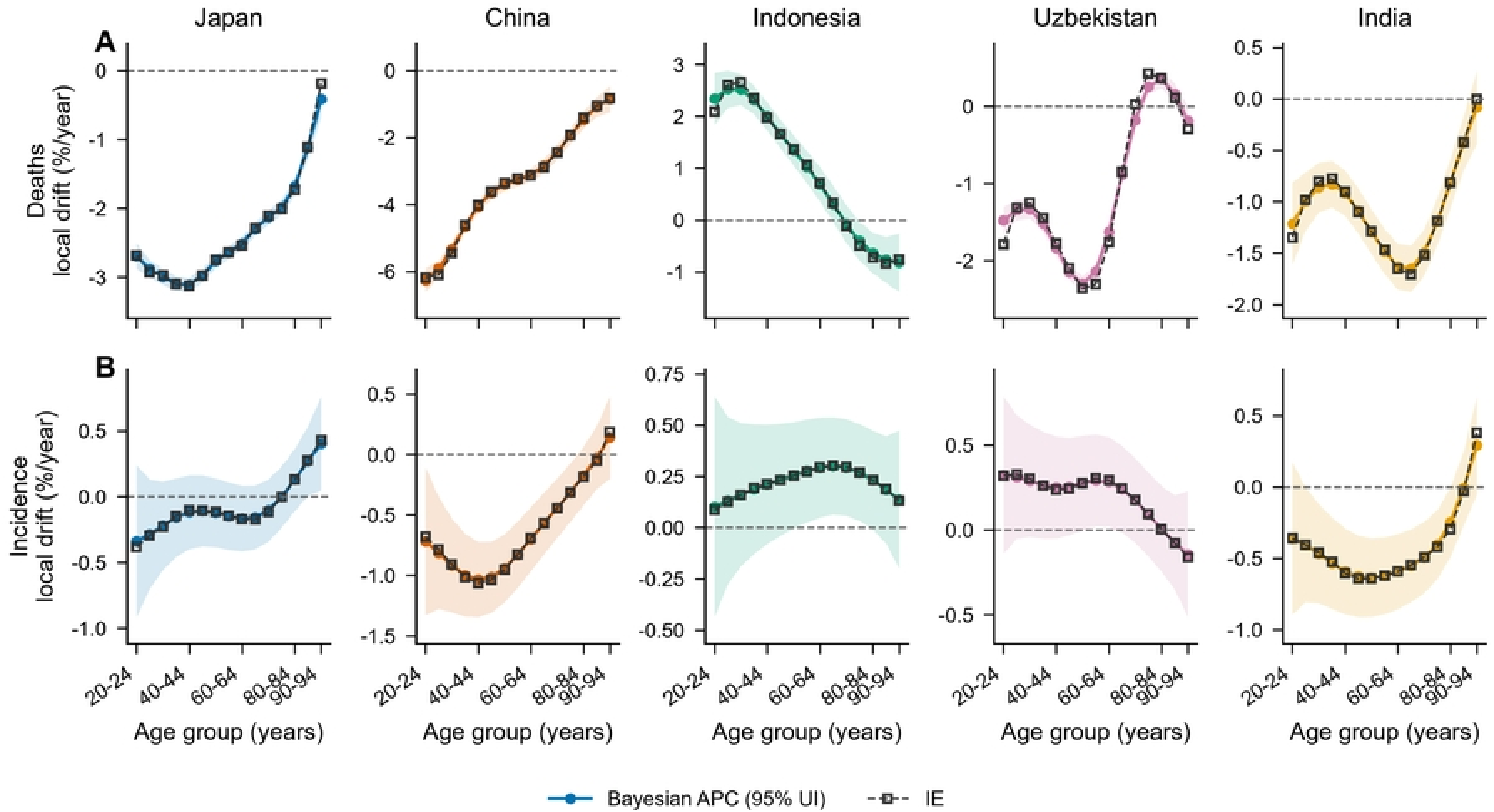
Age-specific local drift in CKD mortality and incidence in five Asian countries, 1990–2023. Coloured points and ribbons show the custom RW2-prior Bayesian APC estimates and 95% uncertainty intervals; open squares show the intrinsic estimator. Dashed lines indicate zero drift. Both sexes, total CKD.

### Sex-stratified analysis (indicative evidence under simulated-draw scenarios)

Figure 5 presents, as indicative evidence based on simulated draws, the draw-derived probability that the male-to-female rate ratio exceeds one, for eight ten-year age bands in each country. Under the sign-flip exchangeability assumption, the signed-sum statistics for deaths (+15.03 to +15.06 across correlation scenarios) yielded a plus-one-corrected one-sided permutation tail probability of 0.0005 for each scenario; those for incidence (−2.32 to −2.33) yielded tail probabilities of 0.023–0.027. Under these simulation scenarios, the pattern formed a two-sided mirror—male excess on the mortality side and female excess on the incidence side. The male mortality excess is directionally consistent with clinical literature reporting higher mortality among men with predialysis CKD [14]; the simulated-draw female incidence pattern is reported separately and is not a direct replication of prevalence-based sex differences. On the cross-sectional track, Uzbekistan showed the most systematic female incidence excess, spanning six consecutive age bands from 20–29 to 70–79 (draw-derived probabilities 0.87–0.99; median M/F ratio as low as 0.66); India showed female incidence excess at ages 20–39 (median M/F ratios 0.71–0.73; draw-derived probabilities 0.90–0.93) and again at 60–79; no deaths cell in any country showed strong female excess; and Japan showed male mortality excess in all eight bands (P(M/F > 1) > 0.9). On the trend track, the strongest signal was in Indonesia, where female mortality at ages 20–29 rose relative to male mortality with a draw-derived probability of 0.957; weaker trend-track signals appeared in Japan, India, and Uzbekistan (draw-derived probabilities 0.82–0.978; Supplementary S4). Cause attribution identified hypertension-attributed CKD as the leading cause of China’s male mortality excess (M/F ratio 2.29 at ages 20–29; 2.71 at 30–39) (Supplementary S4); cause-specific M/F incidence-rate ratios for Uzbekistan and young Indian bands are shown in Figure 6.

**Fig 5.**
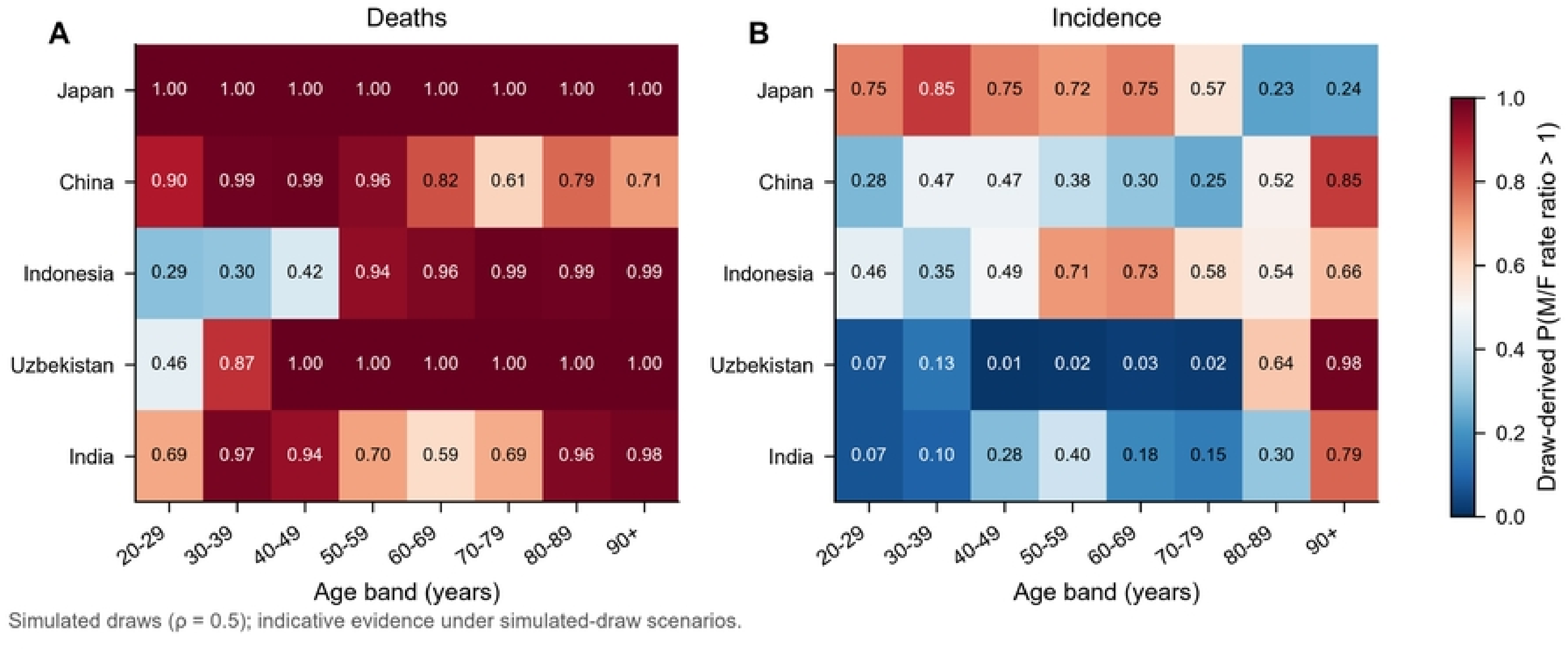
Sex-disparity heatmap: draw-derived probability P(M/F rate ratio > 1) by country and age band, 2023; deaths (left) and incidence (right). Simulated draws (ρ=0.5 shown); indicative-evidence grade per the study-defined conclusion-tiering protocol.

**Fig 6.**
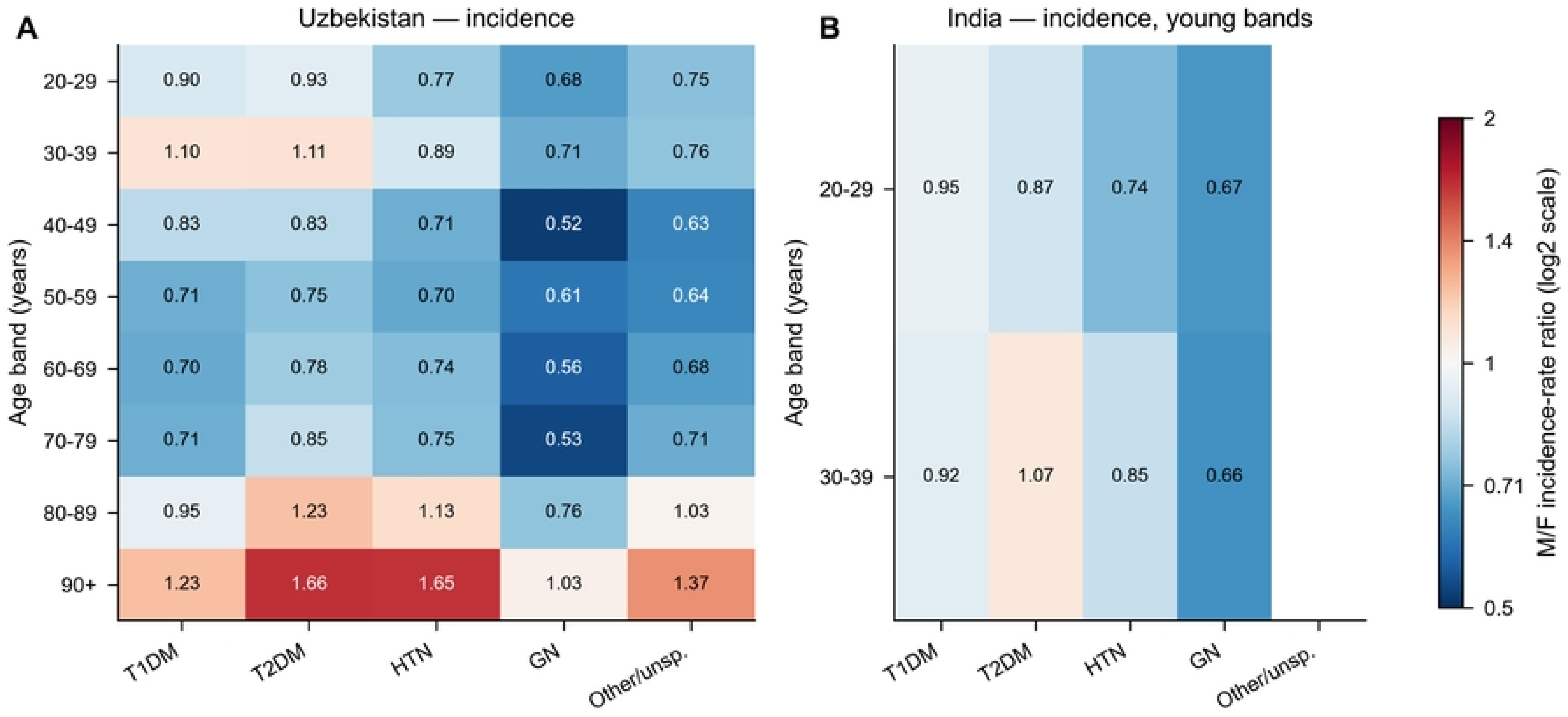
Cause-specific male-to-female (M/F) incidence-rate ratios in Uzbekistan (all age bands) and India (20–39 years), 2023. Cell values are population-weighted point-estimate ratios; the diverging colour scale is centred at M/F = 1 on the log2 scale. Selection of the Indian bands was informed by the simulated-draw analysis.

Global tail probabilities remained within the same ranges across the correlation grid, but 6 of 40 deaths cells and 7 of 40 incidence cells crossed strong-direction classification thresholds (Supplementary S4, Figure S4-1). Global summaries are therefore emphasised over cell-level labels, subject to the sign-flip exchangeability assumption.

### Convergent evidence for a young-adult signal in Indonesia

The three modules showed consistent directionality in Indonesia. Module A identified the only positive rate effects on both sides and a rising YLL/YLD ratio; module B located a reversed local-drift gradient (mortality +2.42% per year at ages 20–39); and module C, at the indicative-evidence level, a trend-track female mortality excess at ages 20–29 (probability 0.957). Because modules B and C summarise the same underlying age–cohort cells, their agreement is descriptive rather than independent corroboration; even so, the alignment localises Indonesia’s adverse signal to working-age and young-adult segments.

### The five-country pattern profiles

Table 2 summarises the three module outputs. Japan shows sustained all-age mortality decline with stagnant incidence and the strongest male mortality excess. China shows rapid dual-side improvement, steepest at young ages, with residual burden skewing toward older men with hypertension-attributed CKD (M/F up to 2.71). India shows dual-side improvement at a slower pace, with sex-specific offsets running in opposite directions at young and old ages. Indonesia shows the only positive rate effects on both sides, concentrated in working ages. Uzbekistan shows a borderline demographically driven pattern dominated by possible cause-of-death redistribution artefacts—54.7% of deaths in the other-and-unspecified subcause in 2023—and is graded as weak-to-moderate evidence.

**Table 2.** Five-country CKD pattern profiles: comparison across the three modules. Classification thresholds study-defined before analysis (26 October 2026).

| **Country** | **Module A: dual-side pattern (decomposition, 1990→2023)** | **Module B: net/local-drift pattern (APC estimable functions)** | **Module C: sex-stratified assessment (indicative)** | **Dominant causes (rate-effect split)** | **Pattern summary (evidence grade)** |
|---|---|---|---|---|---|
| Japan | Stable incidence with mortality-side improvement: incidence ASR +0.5%, mortality ASR −32.8% | Mortality net drift −2.36%/yr, incidence −0.08%/yr; mean local drift −2.91%/yr at 20–39 y vs −1.30%/yr at 75+ y; cohort RR display only | Strongest male mortality excess of the five (8/8 bands P>0.9); female relative rise in 20–29 mortality trend (P=0.92) | T2DM and hypertension dominate the residual rate effect | Moderate evidence (A/B concordant; C indicative): sustained all-age mortality decline with stagnant incidence; burden concentrated at old ages |
| China | Dual-side improvement: mortality ASR −52.3%, incidence ASR declining; mortality-side rate effect s_D=−3.0; combined demographic push ≈4× the net change | Steepest mortality net drift (−3.37%/yr); mean local drift −5.54%/yr at 20–39 y vs −1.34%/yr at 75+ y | Male mortality excess at 30–59 (P>0.9); hypertension-attributed M/F ratio consistently highest (up to 2.71) | T2DM, hypertension | Moderate evidence (A/B concordant; C indicative): rapid dual-side improvement at young ages; residual burden concentrating in older men with hypertension-attributed CKD |
| India | Dual-side improvement: mortality ASR −28.9%; incidence-side rate effect also negative (s_I=−0.34) | Both drifts shallowly negative (mortality −1.07%/yr, incidence −0.42%/yr); mean mortality local drift −0.98%/yr at 20–39 y vs −0.63%/yr at 75+ y | Female incidence excess at young bands (P≈0.9); female relative rises in both mortality and incidence trends at 60+ | T2DM dominant | Moderate evidence (A/B concordant but shallow; C indicative): dual-side improvement at the slower pace of the two dual-improvement countries; sex-specific offsets in opposite directions at young and old ages |
| Indonesia | Demographically driven: the only country in this comparison with positive rate effects on both sides; the only country in this comparison with a rising YLL/YLD ratio (4.95→5.76, shift toward the fatal end) | Both drifts positive (mortality +0.93%/yr, incidence +0.22%/yr); reversed mortality local-drift gradient (+2.42%/yr at 20–39 y vs −0.66%/yr at 75+ y) | Female relative rise in 20–29 mortality trend (P=0.957, concordant with module B); male mortality excess at 50+ | T2DM, other/unspecified | Moderate evidence (A/B concordant; C indicative): the only country in this comparison with positive rate effects on both sides, concentrated in working ages |
| Uzbekistan | Demographically driven (borderline: s_D=−0.238, 0.012 short of the −0.25 threshold, disclosed per the study-defined rule); other/unspecified 54.7% of deaths (2023, ≥20 y frame, highest of the five) | Mortality net drift −1.08%/yr, incidence +0.19%/yr; mean mortality local drift −1.42%/yr at 20–39 y vs +0.15%/yr at 75+ y | Systematic female incidence excess across adult ages (six bands, P=0.87–0.99); female relative rise in old-age mortality trend | Other/unspecified dominant (54.7%); weak named-subcause signals | Weak-to-moderate evidence (borderline classification + subcause-structure warning): pattern reading most affected by garbage-code redistribution; artefact-first discipline applied in the Discussion |

1. Dual-side classification thresholds (s=±0.25) and the borderline rule were analyst-defined on 26 October 2026 and were not externally preregistered; the ±0.20 and ±0.30 sensitivity analyses were post hoc.
2. Module B columns report estimable functions (net/local drift) from the IE and custom RW2-prior Bayesian APC estimators. Net-drift signs were concordant in all 30 analysis units; four of 450 age-specific cells had opposite local-drift signs, as reported in the Results and Supplementary S3. Disagreement was not an exclusion criterion. Cohort rate ratios are display-only because their levels and linear-trend partition depend on model constraints.
3. Module C entries are draw-derived probabilities under simulated draws (indicative-evidence grade); 6–7 of 40 cells crossed strong-direction classification thresholds across ρ∈{0,0.3,0.5,0.7}. Plus-one-corrected one-sided permutation tails were 0.0005 for deaths in every ρ scenario and 0.023–0.027 for incidence; these global summaries remain conditional on the sign-flip exchangeability assumption.
4. Uzbekistan row follows the artefact-first discipline: other/unspecified share 54.7% (2023, ≥20 y frame); rate-effect interpretation prioritises redistribution artefacts.

## Discussion

### Principal findings

Across five countries spanning the Asian development gradient, CKD burden trajectories diverged into three patterns: dual-side improvement (China, India); stable incidence with mortality-side improvement (Japan); and demographic drive, with uniquely positive dual-side rate effects in Indonesia and a borderline mortality side in Uzbekistan. The divergence concentrated where standard monitoring rarely looks: working-age and young-adult segments—mortality rising at 2.42% per year at ages 20–39 in Indonesia—and the sex structure, a two-sided mirror of male mortality excess and female incidence excess. Each pattern implies a different intervention entry point.

### Comparison with previous GBD studies

This study complements the regional description by Chun and colleagues [4]: their frame mapped the Asian burden across the five GBD regions, and ours samples one country from each, evaluating national age-structured patterns within that map. Where they documented elevated Southeast Asian mortality and a higher DALY burden among females under 35 years in South and Southeast Asia, our decomposition shows that the Southeast Asian pattern is not merely a higher level but a different configuration—positive rate effects on both sides in Indonesia—and our draw-level analysis provides an uncertainty-qualified assessment of sex-pattern divergence (female incidence excess, tail P = 0.023–0.027; male mortality excess, P = 0.0005). Relative to single-country studies [5], the parallel design places China’s young-age improvement and Indonesia’s reversed gradient on one spectrum. Our findings also intersect hypertension-attributed CKD subtype analyses in East Asia [15], kidney–cardiovascular burden work [16], and early-onset CKD studies [17], but examine subcause attribution, age patterns, and sex structure within one framework.

### Mechanistic interpretation of the five-country typology

The typology is a descriptive heuristic with study-defined thresholds, not a mechanism-based classification; the hypotheses below are offered with explicit alternatives. China’s dual-side improvement, with hypertension-attributed CKD dominating its residual male mortality excess (M/F ratio up to 2.71 at ages 30–39), may be considered alongside the documented decline in sodium intake among Chinese adults between 1991 and 2015 [18]. This ecological concordance does not establish causation; changes in risk-factor management and cause-of-death assignment remain plausible alternatives, although the sensitivity decomposition found no change in the study-defined classifications.

Indonesia’s young-adult mortality pattern may be considered alongside Indonesian survey evidence linking higher sugar-sweetened-beverage–derived caloric intake with a higher probability of diagnosed type 2 diabetes [19]. This evidence does not establish a temporal shift towards younger-onset diabetes or a causal explanation for the CKD trend. Indeed, a separate national analysis found lower diabetes prevalence at the same age in younger birth cohorts, arguing against a uniform shift towards younger-onset diabetes [20].

Indonesian national survey data also linked diabetes history with CKD at the provincial level, but their cross-sectional ecological design cannot establish individual-level causation or explain the GBD age gradient [21]. CODEm modelling updates are another possible explanation; the data-quality panel found no redistribution event explaining the 2019–2021 spike, and Indonesia’s residual subcause share was the lowest and most stable of the five (21.2–22.3%), but these readings cannot be separated without verified draws and external validation. Japan’s flat incidence and mortality-side improvement occurred in the context of a large, long-established dialysis system [22]. Dialysis access is one plausible contextual explanation, but its contribution to the observed mortality trend cannot be identified from these ecological data, and the mortality-side rate effect should not be interpreted as a direct measure of case fatality. The crude mortality-to-incidence ratio, however, rose from 0.038 to 0.053—a compositional effect rather than a conflict: because CKD mortality concentrates at older ages than incidence, Japan’s exceptional population ageing inflates crude deaths faster than crude cases even as the age-standardised mortality rate falls. Both age-structured modules net out this composition effect and agree in direction; the crude ratio is demography-dominated and not evidence of worsening case fatality. A further caveat is artefactual: Japan’s subcause series show two opposite-direction redistribution events—a rise in the other-and-unspecified share over 1996–1998, with a matching decline in the hypertension-attributed share, then a 35.9% jump in glomerulonephritis-attributed mortality at 2016–2017—mirrored by the residual share’s bulge and fall (50.6% in 2001 to 23.2% by 2023), so Japan’s subcause-level trends are segment-wise recoding-affected though the all-cause pattern is robust.

India’s slow, flat improvement across ages suggests diffuse, system-level gains rather than any concentrated intervention. Across all five, the age band concentrating the mortality-side rate effect shifted broadly younger from the high-SDI to the middle-SDI countries—75–84 years in Japan, 65–79 in China, 60–74 in India, 45–59 in Indonesia, and 50–64 in Uzbekistan—suggesting that where the fatal burden sits in the age structure is itself a marker of transition stage.

### Uzbekistan: an artefact-first reading

Uzbekistan’s borderline classification (s_D = −0.238, 0.012 short of threshold) must be read artefact-first. Four of the five subcause mortality series registered their largest year-to-year jump at the same 2012–2013 boundary, all downward (−21.6% to −31.6%); this coincidence raises the possibility of cause-of-death redistribution or a model update and warrants caution [23]. The specific cause of the 2012–2013 change remains unresolved; the 2005 spike and the stalled older-age mortality drift (+0.15% per year) should likewise be interpreted cautiously. Structurally, 54.7% of CKD deaths remained in the other-and-unspecified subcause in 2023—the highest of the five—so the explanatory ceiling of subcause attribution is locked by design. We grade the pattern as weak-to-moderate evidence; its most defensible signal, the systematic female incidence excess spanning six age bands, warrants targeted investigation once verified draws are available.

### Public health implications

The typology maps onto distinct intervention entry points. Dual-side-improvement countries (China, India) should consolidate hypertension and diabetes control while managing the residual concentration of burden—older men with hypertension-attributed CKD in China’s case. Demographically driven countries should prioritise primary prevention. Indonesia’s young-adult signal deserves priority for prospective confirmation—positive rate effects on both sides, the only rising YLL-to-YLD ratio (4.95 to 5.76), and consistent directionality across all three modules—with age-appropriate prevention and detection in working-age and young-adult populations, integrated with diabetes programmes. Because indiscriminate population screening has uncertain benefits, detection should prioritise people with diabetes, hypertension, or other CKD risk factors and ensure confirmatory testing and long-term management [24,25]. For Uzbekistan, the priority is upstream: investment in vital registration and cause-of-death certification.

## Methodological strengths

Four features distinguish the analysis. First, the Shapley decomposition is exactly additive by construction (maximum closure error 1.5 × 10⁻⁸), and subcause attribution follows by linearity. Second, the APC module anchors inference on estimable functions and reports concordance and discrepancies under two estimators, avoiding the constraint-dependence that undermines conventional APC reporting; because both estimators use the same panels, their agreement is an internal robustness check, not independent validation. Third, with verified IHME draws unavailable, sex-stratified findings are graded as indicative evidence under fully disclosed simulated-draw scenarios, and global tail probabilities were stable across all four assumed correlations. Fourth, the typology is robust to the residual cause category: excluding the other-and-unspecified subcause left all ten deaths-side and incidence-side classifications unchanged.

## Limitations

Several limitations bound the interpretation. The one-country-per-region frame trades representativeness for contrast: findings for Indonesia should not be generalised to Southeast Asia. The analysis is ecological throughout, and all inference is conditional on the GBD model structure. The sex-stratified module rests on simulated draws that cannot reproduce the full IHME covariance; the shared within-band deviation and independent endpoints are scenarios, not estimated covariance, and the sign-flip procedure assumes exchangeable independent signs across 40 cells. Cell-level findings carry wider tolerance than global summaries, as 6 of 40 deaths cells and 7 of 40 incidence cells crossed strong-direction thresholds. The ±0.25 cut-offs are analyst-defined heuristics, not preregistered biological thresholds; Uzbekistan’s threshold dependence means the continuous share should be prioritised. Agreement between the two APC estimators is an internal robustness check. The custom Bayesian APC uses a weighted log-Gaussian approximation, GCV selection, an independent-annual-error scenario, and equally weighted drift regressions. Prevalence subcause contributions were not exactly additive (maximum discrepancy 15.7%, Japan), so prevalence was excluded from exact subcause-closure claims. Our data-quality proxies are bounded: official GBD data-density series were unavailable and were replaced by internal proxies, and narrow intervals where redistribution events occurred should not be read as data reliability. Finally, the cautious interpretation of Uzbekistan remains a hypothesis about the data rather than about the population.

## Conclusions

Between 1990 and 2023, CKD burden in five Asian countries diverged into three patterns—dual-side improvement, stable incidence with mortality-side improvement, and demographic drive—rather than one rising story at different speeds. The divergence concentrates in young-adult and working-age segments and in the sex structure, most acutely in Indonesia, where worsening young-age signals and an indicative female mortality trend-track signal warrant prospective confirmation. Pattern-aware surveillance—decomposing both sides of the burden, reading cohorts through estimable functions, and grading sex-difference evidence at the draw level—offers a transferable template for differentiated intervention planning.

## List of abbreviations

APC: age-period-cohort
ASR: age-standardised rate
BAPC: Bayesian age-period-cohort
CKD: chronic kidney disease
CODEm: Cause of Death Ensemble model
DALY: disability-adjusted life-year
GATHER: Guidelines for Accurate and Transparent Health Estimates Reporting
GBD: Global Burden of Disease
GCV: generalised cross-validation
IE: intrinsic estimator
IHME: Institute for Health Metrics and Evaluation
INLA: integrated nested Laplace approximation
M/F: male-to-female
M/I: mortality-to-incidence
RR: rate ratio
RW2: second-order random walk
SDI: Socio-demographic Index
UI: uncertainty interval
YLD: years lived with disability
YLL: years of life lost

## Data Availability Statement

No data was generated by this study. The following existing data sources were used: (i) Global Burden of Disease Study 2023 (GBD 2023) Chronic Kidney Disease Mortality, Prevalence, and DALY Estimates 1990-2023, from the Institute for Health Metrics and Evaluation (IHME) Global Health Data Exchange (GHDx; record 597272), available via https://doi.org/10.6069/BNCJ-5T64; and (ii) Global Burden of Disease Study 2023 (GBD 2023) Socio-Demographic Index (SDI) 1950-2023, from IHME GHDx, available via https://doi.org/10.6069/BCX2-VV69.

Estimates were extracted through the GBD Results Tool (https://vizhub.healthdata.org/gbd-results/). These third-party data are publicly downloadable for non-commercial use under the IHME Free-of-Charge Non-Commercial User Agreement, subject to its terms; the authors had no exclusive access to them and are not the sole point of contact for obtaining them.

All analysis code, simulation parameters and random seeds, and derived intermediate tables are provided as supporting information accompanying this manuscript and are freely available without restriction. Supporting information files are kept below 20 MB each; the authors are not the sole point of access to any data or materials required to reproduce the reported results.

## Author contributions

T.Z. and P.L. conceived and designed the study; T.Z., L.G., L.Z., L.K., J.X. and X.W. acquired and analysed the data; X.F. and P.L. verified numerical outputs and references; T.Z. drafted the manuscript; P.L. supervised the work and critically revised the manuscript. All authors read and approved the final version.

## Acknowledgments

We thank the Institute for Health Metrics and Evaluation and the GBD collaborators for providing publicly available data.

## Supporting information captions

**S1 Appendix. Structural data audit, age-standardisation details, dual-estimator APC comparisons, sex-disparity sensitivity analyses, data-quality panel, simulated-draw algorithm, GATHER checklist, supplementary figures, and code documentation (.docx).**

**S2 Data (.zip archive of .csv and .json files), including GBD 2021 standard-population weights and renormalised ≥20-year weights, derived age-standardised rates, decomposition results, post hoc threshold-sensitivity results, APC estimable functions, sex-stratified results, correlation-sensitivity results, and data-quality outputs.**

S3 Code (.zip archive). All analysis code (Python), the simulated-draw algorithm and random seeds, pipeline configuration, and figure-generation scripts, with a README and reproducibility instructions.

